# “Choose to Move” in cities: Supporting ethnoculturally diverse groups of older adults to stay active and connected

**DOI:** 10.64898/2026.12.21.26371129

**Authors:** Heather Macdonald, Lindsay Nettlefold, Thea Franke, Diya Chowdhury, Harveen Basra, Joanie Sims Gould, Heather McKay

## Abstract

Community-based health-promoting programs in cities support healthy and active aging and foster stronger social connections among older adults. However, implementation planning is essential to ensure equitable access for ethnoculturally diverse older adults who are historically underserved by these initiatives. With community partners, we conducted a type 2 hybrid effectiveness-implementation study to evaluate a health-promoting program for older adults, Choose to Move (CTM), adapted for ethnocultural populations. Thirteen trained activity coaches at 8 community organizations in Metro Vancouver, Canada delivered 37 adapted CTM programs to 492 Punjabi-, Farsi-, Spanish- and Chinese (Mandarin and Cantonese)-speaking older adults, 450 of whom were evaluated (49-94 years, 79.3% women). Coaches and older adults completed self-report questionnaires that assessed implementation indicators (e.g., dose, fidelity, adaptation). Older adults also completed self-report questionnaires that assessed physical activity (PA), mobility, social isolation, and loneliness before and after participating in CTM. Across all adapted programs, implementation indicators demonstrated that CTM was delivered as intended. Post-CTM, PA (+1.6 days/week of ≥30 min/day; 95% CI: 1.3, 1.8), odds of meeting PA guidelines (odds ratio (OR)=5.8; 95% CI: 3.7, 9.2), and social isolation score (+1.2; 95% CI: 0.8, 1.6; indicates decrease in social isolation) increased while odds of mobility limitation decreased (OR=0.53; 95% CI: 0.33, 0.85). Loneliness score did not change significantly post-CTM. Our findings demonstrate the importance of equitable access to, and implementation of, effective health-promoting programs for ethnoculturally diverse older adults in cities. We provide a foundation for scaling up CTM with community partners that serve ethnoculturally diverse groups.

**Highlights:**

- Adapted Choose to Move (CTM) was implemented successfully in four ethnocultural communities.
- Adaptation did not compromise fidelity to CTM’s core functions.
- CTM improved participants’ physical activity and mobility and reduced their social isolation.
- Community partners are key to equitable access to health-promoting programs in cities.

## Introduction

Population aging (Canadian Institute for Health Information, 2026) and ethnocultural diversity (Statistics Canada, 2022) are reshaping the health promotion needs in Canadian cities. Ethnoculturally diverse older adults in Canada are at elevated risk for physical inactivity (Lang et al., 2026), social isolation, and loneliness (Johnson et al., 2019). Community-based health-promoting programs support healthy, active aging and foster stronger social connections and enhanced community participation (Tcymbal et al., 2022). However, intersecting systemic factors (e.g., discrimination and a lack of culturally attuned research practices) have historically excluded ethnoculturally diverse older adults from meaningful representation in health-promotion research and practice (Ali et al., 2023; Khan and Kobayashi, 2015). Most health-promoting programs were developed and evaluated with white, English-speaking older adults (Zubala et al., 2017). This ‘one (cultural) size fits all’ approach (Doyle and Hungerford, 2014) does not meet the needs of ethnoculturally diverse communities. To reduce health inequities that predominate in health-promoting programs in Canadian cities, it is essential to plan for implementation in different ethnocultural contexts (Baumann and Cabassa, 2020; Ottoni et al., 2026). We use the term “ethnocultural” to intentionally emphasize both the shared ethnic heritage and the deeper cultural elements, such as values, beliefs, language, traditions, norms, and ways of knowing, that define a group (Bernal et al., 2014).

As implementation and scale-up science researchers, our team heeded the call of leaders in the field to consider health equity in all aspects of our work (Baumann and Cabassa, 2020; Brownson et al., 2021; Kerkhoff et al., 2022). For our Canadian Institutes of Health Research (CIHR) Healthy Cities Research Initiative (HCRI) – Implementation Science Team Grant in Healthy Aging, we adopted a ‘health equity lens’ (Kerkhoff et al., 2022). Specifically, with community partners we adapted our flagship evidence-based health-promoting program, Choose to Move (CTM), for ethnoculturally diverse older adults living in large cities in British Columbia (BC), Canada.

Choose to Move is a flexible, choice-based, coach- and peer-supported health-promoting program for low-active, community-dwelling older adults (https://choosetomove.ca). During the CTM program, trained activity coaches (“coaches”) guide participants to set physical activity goals, address barriers to physical activity, and choose physical activities in their communities that suit their personal preferences, abilities and resources. Since 2015, we have worked with community organizations to scale up CTM across BC (McKay et al., 2018; Nettlefold et al., 2023). Scale up is “the process by which health interventions shown to ‘work’ on a small scale or under controlled conditions are expanded under real world conditions into broader policy or practice” (Milat et al., 2015). From the outset, we tailored CTM to different contexts to ensure successful scale up (Chambers et al., 2013). To do so we used an integrated and iterative knowledge translation (iKT) approach (Bowen and Graham, 2013). Over ten years we progressed from a translational formative evaluation through a series of systematic adaptations (“process of thoughtful and deliberate alteration to the design or delivery of an intervention, with the goal of improving its fit or effectiveness in a given context” (Wiltsey Stirman et al., 2019)). We demonstrated that CTM could be implemented with fidelity at increasingly larger scale (Gray et al., 2020; McKay et al., 2023), virtually during acute COVID-19 restrictions (Gray et al., 2022; Gray et al., 2023), and at lower cost while maintaining effectiveness (Nettlefold et al., 2024; Szewczyk et al., 2025). Health benefits for CTM participants—increased physical activity and mobility and diminished feelings of social isolation and loneliness—were maintained across these adaptations (McKay et al., 2023; Nettlefold et al., 2024; Szewczyk et al., 2025).

Despite a decade of scaling up CTM into different communities and engaging more than 6500 older adults (as of July 2022), the program reached mostly white women in major urban centres (McKay et al., 2018; McKay et al., 2023; Nettlefold et al., 2024). To address this inequity, our HCRI sought to engage different ethnocultural groups of older adults who lived in Metro Vancouver, BC. Metro Vancouver is comprised of 21 municipalities; Vancouver and Surrey are the first and second most populous cities in the region, respectively. First, we partnered with community organizations (in Surrey and Vancouver) that served South Asian Punjabi-speaking older adults (Macdonald et al., 2026). South Asians comprise the largest racialized immigrant group in BC (Statistics Canada, 2023). Elsewhere we describe the community-based participatory research (CBPR) approach (Wallerstein and Duran, 2018; Wallerstein et al., 2020) we used to adapt CTM. We also highlight the importance of community partnerships, ethnocultural tailoring of the CTM program and implementation strategies, and language-concordant delivery of CTM (Chowdhury et al., 2026; Macdonald et al., 2026; Ottoni et al., 2026). Implementation strategies are “methods and techniques used to enhance the adoption, implementation, and sustainability of a clinical program or practice” (Proctor et al., 2013).

Pilot data from 68 Punjabi-speaking older adults (Macdonald et al., 2026) showed that the adapted program was acceptable, appropriate and feasible to deliver, and retained fidelity to the *core functions* (Hawe et al., 2004) of CTM. *Core functions* are specific behaviour change techniques (such as goal setting and action planning (Michie et al., 2013)) thought to drive effectiveness of the intervention. Second, we adopted lessons learned from adapting CTM for Punjabi-speaking older adults (Macdonald et al., 2026). Specifically, with new community partners we implemented CTM in three ethnoculturally diverse groups of older adults (Farsi-, Spanish-, and Chinese (Mandarin and Cantonese)-speaking) while continuing to deliver more CTM programs in the Punjabi-speaking community.

Our current study has co-primary aims related to implementation and effectiveness of the adapted CTM program. We assessed *implementation* of the adapted CTM program across four different ethnocultural groups of older adults to i. determine whether the program was implemented with fidelity (primary implementation outcome) and ii. describe implementation indicators associated with delivery (i.e., dose delivered/received, adaptation, participant responsiveness, self-efficacy; secondary implementation outcomes). We also assessed whether the adapted CTM program increased physical activity (primary effectiveness outcome) and mobility and decreased feelings of social isolation and loneliness (secondary effectiveness outcomes).

## Methods

### Study design

We used a type 2 hybrid effectiveness-implementation study design (Curran et al., 2012) as in previous CTM studies (McKay et al., 2018; McKay et al., 2023; Nettlefold et al., 2024). We collected data pre- and post-intervention for all 37 adapted programs delivered between August 2024 and August 2026. The UBC Behavioural Research Ethics Board approved all study procedures (H22-03385), and we registered the trial (ClinicalTrials.gov registration: NCT06252259). Study data were collected and managed using REDCap (Research Electronic Data Capture) (Harris et al., 2019; Harris et al., 2009) hosted at the University of British Columbia.

### The intervention: Choose to Move

We describe CTM, implementation and participant-level health outcomes, and our phased approach to scale up elsewhere (McKay et al., 2018; Nettlefold et al., 2023). Implementation (Durlak and DuPre, 2008; Wandersman et al., 2008) and scale-up (Yamey, 2011) frameworks and principles (e.g., community partnerships) guided implementation and scale up of CTM in BC across 11 years (2015-present). Large (e.g., YMCA) and small (e.g., neighbourhood houses) community delivery partner organizations (“organizations”) offer the CTM program in person or virtually (e.g., on Zoom). The Active Aging Society (AAS; https://www.activeagingsociety.org) supports organizations to hire coaches who deliver CTM at no cost to participants. An implementation support team (“support team” (Sims-Gould et al., 2022)), housed within the AAS, uses a suite of implementation strategies tailored to build partner organizations’ readiness and capacity (e.g., provides tools, training and ongoing support) to adopt and implement CTM (Franke et al., 2026).

### Ethnocultural adaptation of CTM

We describe our systematic ethnocultural adaptation of CTM for Punjabi-speaking older adults in detail elsewhere (Macdonald et al., 2026). Briefly, we used collaborative, iterative, community-based participatory research methods (Wallerstein and Duran, 2018; Wallerstein et al., 2020) to engage Punjabi-speaking older adults and community organizations in Surrey and Vancouver that serve them. Key ethnocultural adaptions were: integrated South Asian cultural practices (e.g., chai sharing ritual) into group meetings, translated participant-facing materials (e.g., group meeting slides) and evaluation tools into Punjabi, and added pictures to translated questionnaires to improve comprehension (Macdonald et al., 2026). We hired a South Asian, Punjabi-speaking program coordinator who shared relevant cultural and/or linguistic knowledge and lived experience with the community being engaged (“cultural insider” (Suwankhong and Liamputtong, 2015)). They were integral to conducting the ethnocultural adaptation and CTM evaluation, and engaged with all organizations, coaches and participants regularly (i.e., at least bi-weekly with coaches) for the duration of each CTM program.

The relationships developed and maintained with the Punjabi-speaking community facilitated collaboration with other community partners. This supported us to (less formally) adapt CTM for Farsi-, Spanish-, and Chinese-speaking older adults (in Vancouver and North Vancouver, BC). Adaptations varied slightly depending on community partners. For Farsi-speaking older adults a Farsi-speaking activity coach translated all materials (e.g., slides, promotional materials) and advised our team on cultural nuances (e.g., a more culturally relevant program name or tag line). Spanish- and Chinese-speaking activity coaches engaged in a similar process for Spanish- and Chinese-speaking older adults. Chinese programs were delivered in either Mandarin or Cantonese.

#### Participants

Organizations and coaches used a variety of approaches to recruit older adults into adapted CTM programs (e.g., online and print media translated for the intended community, word of mouth, invited participants enrolled in other programs at the organization). Eligible participants were low active (self-reported <150 minutes/week of PA), community-dwelling individuals aged ≥ 55 years, and with no contraindications to PA participation (PA Readiness-Questionnaire+ (Warburton et al., 2011), Get Active questionnaire (Canadian Society for Exercise Physiology, 2017), or physician clearance). All older adults who enrolled in CTM were invited to participate in the optional evaluation. All coaches who delivered adapted CTM programs were informed of the evaluation upon being hired and were invited to participate. All older adults and coaches who volunteered for the evaluation provided informed consent. Invitation letters and consent forms were translated into Punjabi, Farsi, Spanish, Chinese (Mandarin and Cantonese) using Amazon Web Services (https://aws.amazon.com) or a professional translation service (MOSAIC, Vancouver, BC). A support team member fluent in the relevant language reviewed the translated documents for accuracy.

#### Data collection

Evaluation questionnaires for older adults used in previous CTM studies (McKay et al., 2018; McKay et al., 2023; Nettlefold et al., 2024) were translated either by our cultural insider (for Punjabi programs) or MOSAIC (for Farsi, Spanish, and Chinese programs). Translations were reviewed for consistency by support team members fluent in the relevant language(s). CTM participants completed baseline questionnaires (on paper) during the one-to-one consultation and the first group meeting; follow-up questionnaires were completed during the final group meeting. To complete the questionnaires, approximately one third (31.5%) of participants required language-based assistance from the program coordinator, a research assistant, their coach or a peer volunteer. All coaches completed questionnaires electronically via REDCap.

#### Implementation evaluation

Implementation indicators (fidelity, dose delivered, adaptation, and activity coaches’ self-efficacy) were drawn from a proposed minimum data set (McKay et al., 2019). To this list we added dose received (to capture varying attendance levels across older adult participants), participant responsiveness (‘the degree to which the program stimulates the interest or holds the attention of participants’ (Durlak and DuPre, 2008)) and facilitators and barriers to delivery. Similar to our previous studies (McKay et al., 2018; McKay et al., 2023; Nettlefold et al., 2024) coaches completed: 1) a questionnaire after training (one per coach to assess self-efficacy related to program delivery); 2) program delivery questionnaires (one per program to assess fidelity, dose delivered, adaptation, barriers and facilitators to delivery; included option for open-ended responses where coaches could describe program adaptations); and 3) participant engagement questionnaires (one per participant to assess dose received and perceived participant responsiveness). We summarized specific adaptations to the CTM program and implementation strategies based on coaches’ open-ended responses on the program feedback questionnaire that reflected the need for, or rationale behind, program adaptations. We used the FRAME (Wiltsey Stirman et al., 2019) and FRAME-IS (Miller et al., 2021) to capture what was modified, the nature and timing of the modification, the level of delivery affected (e.g., participant-facing materials, program delivery), the goal of the modification, and the rationale (e.g., cultural relevance) (Supplementary File 1).

Older adults completed a program feedback questionnaire at the end of the program (3 months; dose received, participant responsiveness). Most older adults (94.4%) completed paper-based questionnaires at the final group meeting; others (5.6%) completed questionnaires during a telephone call with the program coordinator or a research assistant.

#### Effectiveness evaluation

As in our previous CTM effectiveness evaluations (McKay et al., 2018; McKay et al., 2023; Nettlefold et al., 2024) we assessed sociodemographics (age (participants were given the option to report year of birth or age category instead of current age), gender (Bauer et al., 2017), ethnic origin, years living in Canada, primary language spoken at home, living arrangement (Statistics Canada, 2025), education, prevalence of chronic conditions, self-rated health), physical activity (Macdonald et al., 2022; Milton et al., 2011), mobility limitations (Simonsick et al., 2008), social isolation (range: 0-15 with higher scores indicating less social isolation (Franke et al., 2021)), and loneliness (Hughes et al., 2004) of older adults using self-report questionnaires. For the latter, participants were considered lonely if they scored 6 or higher (range 3-9) (Steptoe et al., 2013). For physical activity, we report the number of days/week of 30 minutes or more of physical activity and the number of participants that met current physical activity guidelines (3 or more days/week of 30 minutes or more of physical activity) (Bauman et al., 2026).

### Data analysis

To attain ≥80% power to detect an increase in physical activity of approximately 1 day/wk as per previous CTM studies (McKay et al., 2018; McKay et al., 2023; Nettlefold et al., 2024) (physical activity by the single-item measure; SD difference = 2.2) with alpha of 0.05, an intraclass correlation for physical activity of 0.05 (to account for the clustered design of participants within programs), and estimated 20% attrition between baseline and 3 months we required 95 participants.

We performed all analyses using Stata (version 19.0; StataCorp, College Station, TX) and used Claude (Version 5 Sonnet, Anthropic) to assist with writing model syntax for Stata do-files. Claude did not have access to study data and did not run any Stata code; the research team made all analytic decisions. We first examined whether participants who were lost to follow-up (i.e., withdrew from CTM or did not complete the evaluation) differed from participants who completed CTM and the evaluation. We used two-tailed chi-squared or Fisher’s exact test for categorical variables (gender, age group, ethnocultural group, education, chronic conditions, household type, self-rated health) and independent sample t-tests for continuous variables (years in Canada and effectiveness outcomes). We performed similar analyses to compare baseline characteristics between age groups (< 75, ≥ 75 years).

As in our previous studies (McKay et al., 2018; McKay et al., 2023; Nettlefold et al., 2024), we describe implementation indicators using percentages, means and ranges where appropriate. Open-ended questionnaire responses were first coded deductively in Microsoft Excel for Microsoft 365 (version 16.115) by a single coder as per FRAME (Wiltsey Stirman et al., 2019) and FRAME-IS (Miller et al., 2021), and using a directed qualitative content analysis approach (Hsieh and Shannon, 2005). The resulting codes were compared, refined, and grouped using inductive thematic analysis (Clarke and Braun, 2017) into five major themes that described common adaptations reported by coaches.

To address program effectiveness, we fit linear mixed-effects models for each continuous outcome variable and mixed-effects logistic regression models for each categorical outcome variable, with time (baseline, 3 months) as a categorical predictor. Given the nested structure of the data (participants within programs, programs within coaches, coaches within delivery organizations), we first fit an empty means model with random intercepts for coach, program, and participant, and examined the intraclass correlation at each level. We did not include a random intercept for delivery organization given that coaches are perfectly nested within organization (i.e., each coach only works at one delivery organization). We tested whether random slopes for time improved model fit using likelihood ratio tests. The random-effects structure was retained where it was estimable and omitted otherwise.

Candidate covariates were identified a priori based on expected associations with physical activity: gender, age group, ethnocultural group, baseline mobility limitation (yes/no), number of chronic conditions (0, 1, ≥2), education (secondary or less, at least some trade/technical school, at least some university), and type of household (alone, same generation, intergenerational, multigenerational). Covariates were added sequentially and retained if they significantly improved model fit by likelihood ratio test (p < 0.05). As per our previous analyses (McKay et al., 2018; McKay et al., 2023; Nettlefold et al., 2024), we tested the age group × time interaction and report exploratory age-specific estimates (obtained using the *margins* post-estimation command in Stata) for outcomes with an age × time interaction at p < 0.10. We assessed model fit graphically using residual plots and, for logistic models, calibration plots and the area under the receiver operating characteristic curve; these indicated acceptable model fit. We used a per-protocol approach, as participants who withdrew from the program also withdrew from the evaluation. Of the sample with baseline data, 72.8% (n=327) completed the 3-month evaluation; we included all available observations under a missing-at-random assumption.

## RESULTS

### Programs and participants

Thirteen activity coaches at 8 organizations delivered a total of 37 adapted CTM programs to 492 participants between August 2024 and August 2026. Of the adapted programs, 19 were Punjabi, 7 were Farsi, 7 were Spanish, and 4 were Chinese. Average group size across all adapted programs was 13 participants (SD 2; range 7-30).

Of 492 CTM participants, 450 (91.4%) consented to be evaluated. We present the flow of participants through the study in Figure 1 and describe baseline characteristics of participants who responded to at least one evaluation question (n=449) in Table 1. Participants were mostly women and aged ≤70 years; the younger age group included a higher proportion of women than the older age group (83.2% vs 69.2%). Four participants were < 55 years, as some partner organizations enrolled younger participants. On average, participants had lived in Canada for 23 years; most were of South Asian ethnic origin, had completed secondary school, lived with at least one chronic condition, and self-rated their health as good or excellent for their age. Compared with South Asian and Latin American participants, a larger proportion of East and Southeast Asian participants were ≥75.

**Figure 1.**
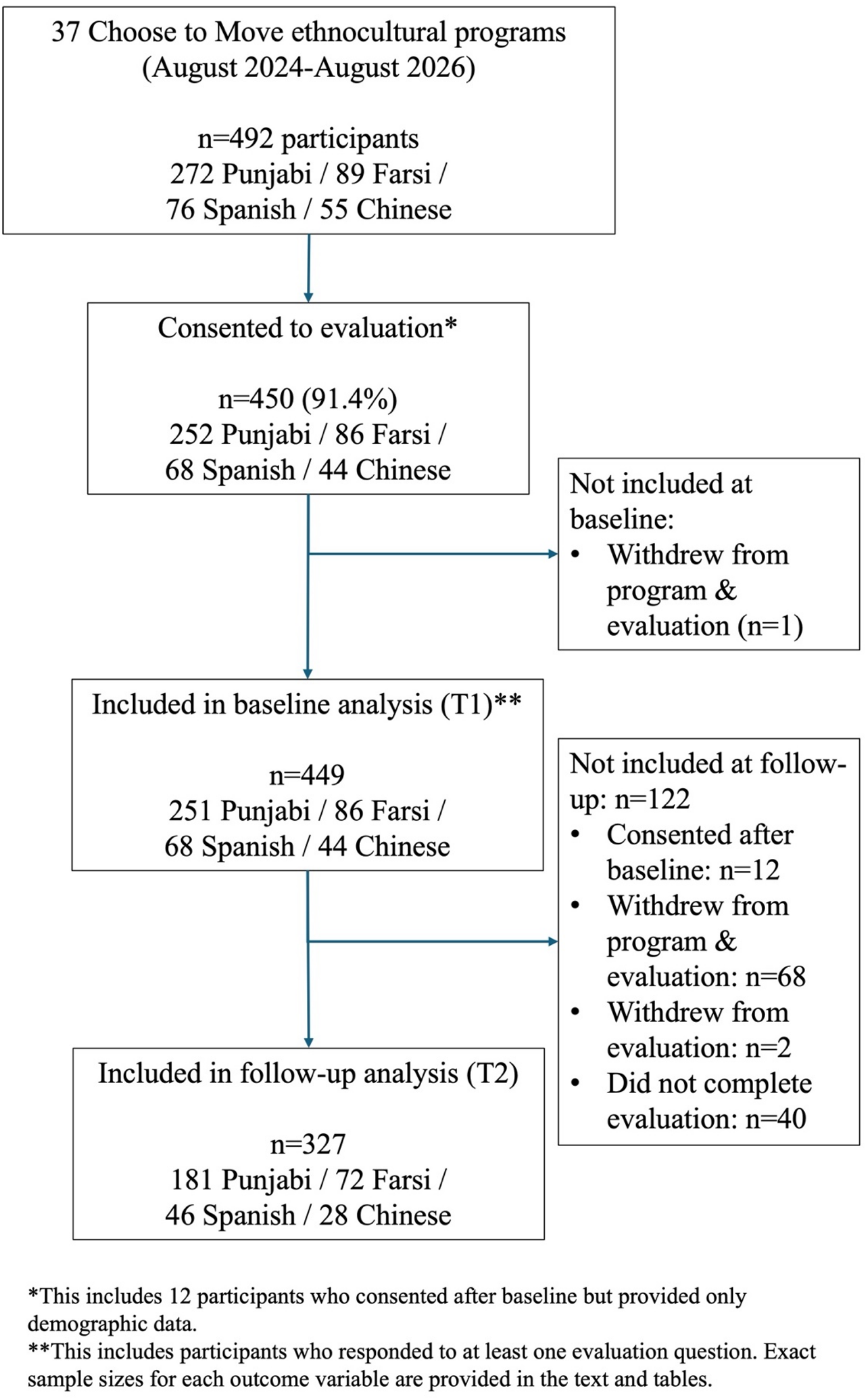
Flow of participants through the Choose to Move study. * This includes 12 participants who consented after baseline but provided only demographic data. ** This includes participants who responded to at least one evaluation question. Exact sample sizes for each outcome variable are provided in the text and tables.

**Table 1.**
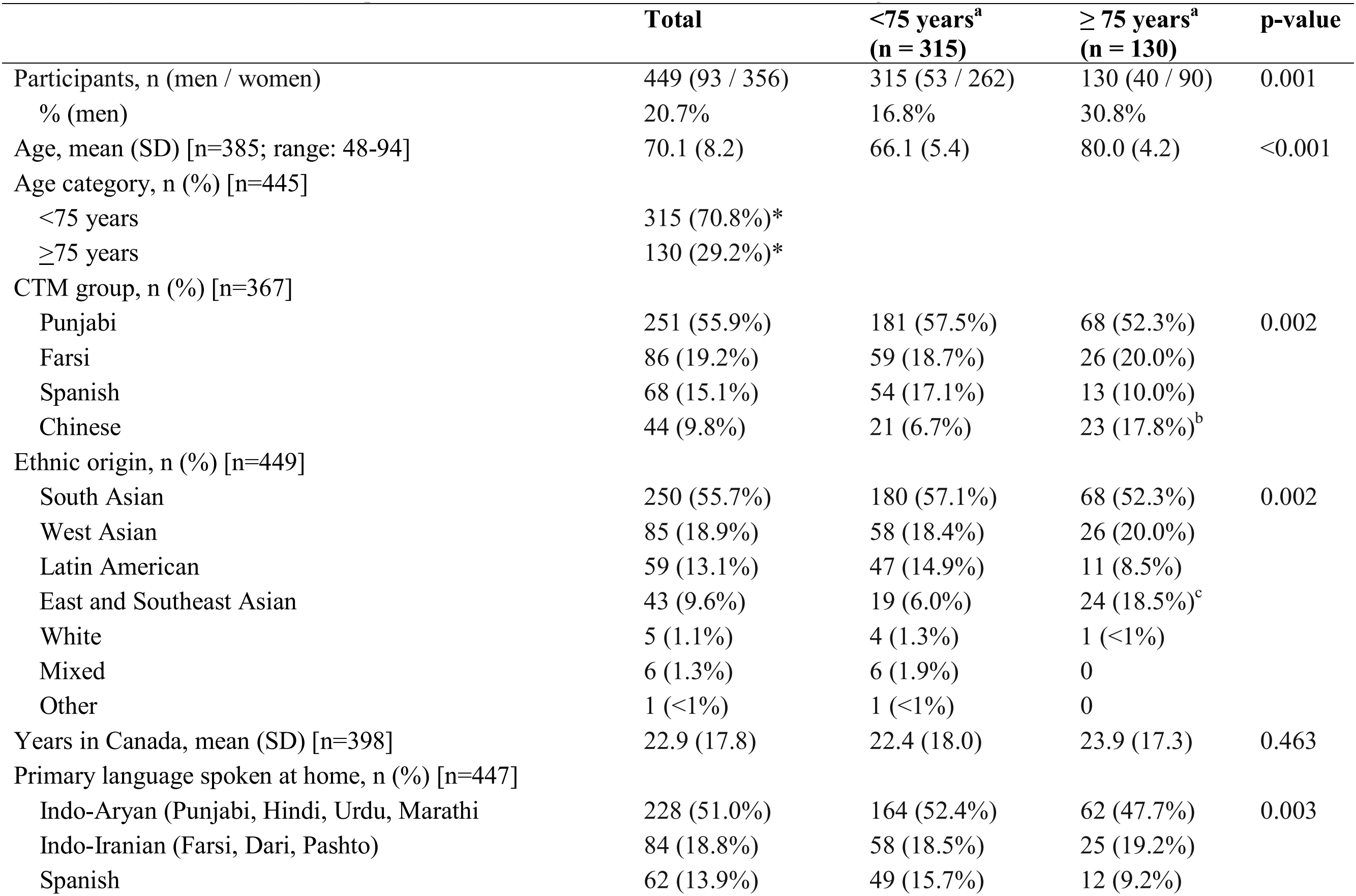
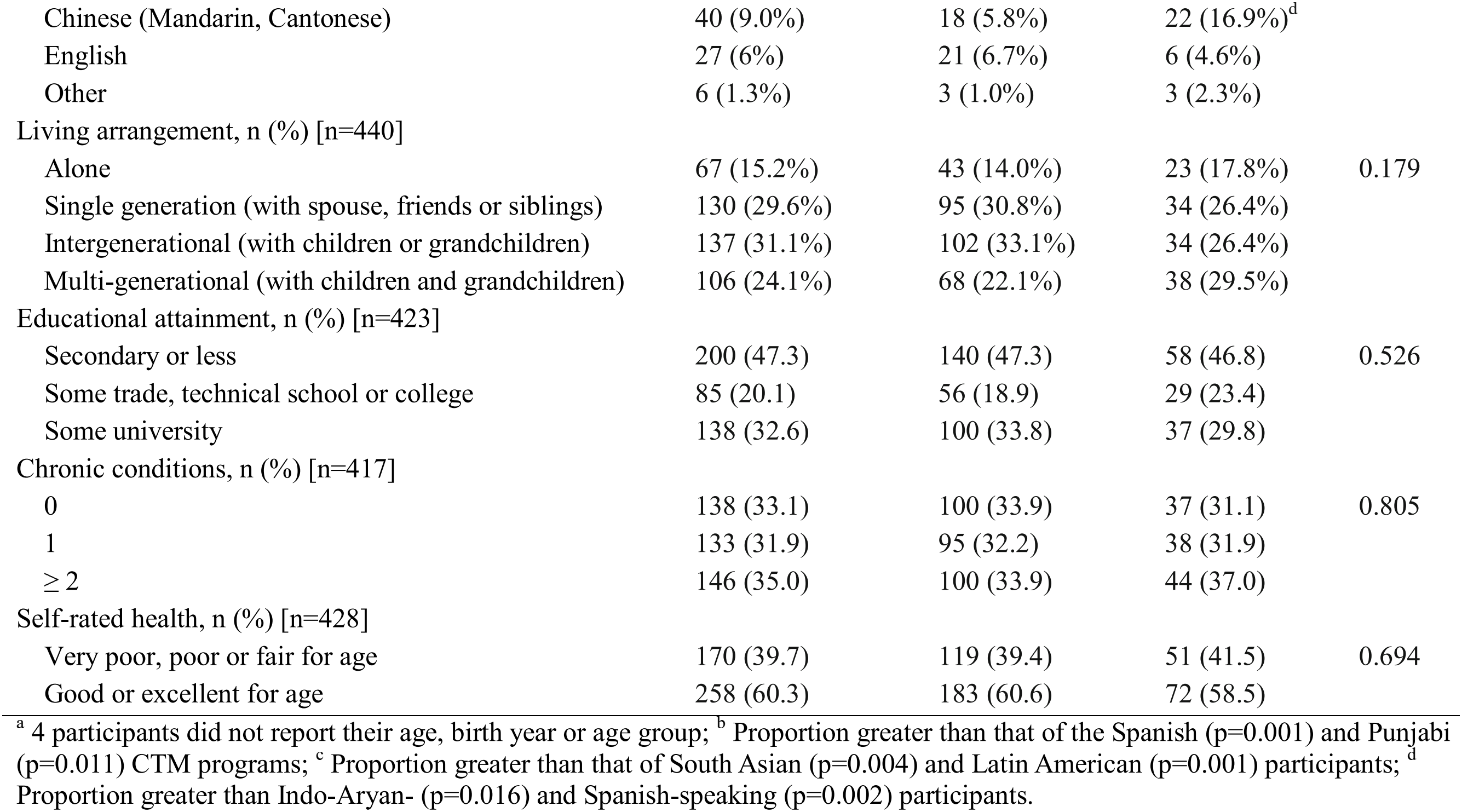
Baseline participant sociodemographic characteristics in the Choose to Move (CTM) ethnocultural cohort. Values are n (%) or mean (standard deviation). Sample size varies across characteristics due to missing data.

|  | **Total** | **<75 years<sup>a</sup><br>(n = 315)** | **≥ 75 years<sup>a</sup><br>(n = 130)** | **p-value** |
|---|---|---|---|---|
| Participants, n (men / women) | 449 (93 / 356) | 315 (53 / 262) | 130 (40 / 90) | 0.001 |
| % (men) | 20.7% | 16.8% | 30.8% |  |
| Age, mean (SD) [n=385; range: 48-94] | 70.1 (8.2) | 66.1 (5.4) | 80.0 (4.2) | <0.001 |
| Age category, n (%) [n=445] |  |  |  |  |
| <75 years | 315 (70.8%)* |  |  |  |
| ≥75 years | 130 (29.2%)* |  |  |  |
| CTM group, n (%) [n=367] |  |  |  |  |
| Punjabi | 251 (55.9%) | 181 (57.5%) | 68 (52.3%) | 0.002 |
| Farsi | 86 (19.2%) | 59 (18.7%) | 26 (20.0%) |  |
| Spanish | 68 (15.1%) | 54 (17.1%) | 13 (10.0%) |  |
| Chinese | 44 (9.8%) | 21 (6.7%) | 23 (17.8%)<sup>b</sup> |  |
| Ethnic origin, n (%) [n=449] |  |  |  |  |
| South Asian | 250 (55.7%) | 180 (57.1%) | 68 (52.3%) | 0.002 |
| West Asian | 85 (18.9%) | 58 (18.4%) | 26 (20.0%) |  |
| Latin American | 59 (13.1%) | 47 (14.9%) | 11 (8.5%) |  |
| East and Southeast Asian | 43 (9.6%) | 19 (6.0%) | 24 (18.5%)<sup>c</sup> |  |
| White | 5 (1.1%) | 4 (1.3%) | 1 (<1%) |  |
| Mixed | 6 (1.3%) | 6 (1.9%) | 0 |  |
| Other | 1 (<1%) | 1 (<1%) | 0 |  |
| Years in Canada, mean (SD) [n=398] | 22.9 (17.8) | 22.4 (18.0) | 23.9 (17.3) | 0.463 |
| Primary language spoken at home, n (%) [n=447] |  |  |  |  |
| Indo-Aryan (Punjabi, Hindi, Urdu, Marathi | 228 (51.0%) | 164 (52.4%) | 62 (47.7%) | 0.003 |
| Indo-Iranian (Farsi, Dari, Pashto) | 84 (18.8%) | 58 (18.5%) | 25 (19.2%) |  |
| Spanish | 62 (13.9%) | 49 (15.7%) | 12 (9.2%) |  |
| Chinese (Mandarin, Cantonese) | 40 (9.0%) | 18 (5.8%) | 22 (16.9%)<sup>d</sup> |  |
| English | 27 (6%) | 21 (6.7%) | 6 (4.6%) |  |
| Other | 6 (1.3%) | 3 (1.0%) | 3 (2.3%) |  |
| Living arrangement, n (%) [n=440] |  |  |  |  |
| Alone | 67 (15.2%) | 43 (14.0%) | 23 (17.8%) | 0.179 |
| Single generation (with spouse, friends or siblings) | 130 (29.6%) | 95 (30.8%) | 34 (26.4%) |  |
| Intergenerational (with children or grandchildren) | 137 (31.1%) | 102 (33.1%) | 34 (26.4%) |  |
| Multi-generational (with children and grandchildren) | 106 (24.1%) | 68 (22.1%) | 38 (29.5%) |  |
| Educational attainment, n (%) [n=423] |  |  |  |  |
| Secondary or less | 200 (47.3) | 140 (47.3) | 58 (46.8) | 0.526 |
| Some trade, technical school or college | 85 (20.1) | 56 (18.9) | 29 (23.4) |  |
| Some university | 138 (32.6) | 100 (33.8) | 37 (29.8) |  |
| Chronic conditions, n (%) [n=417] |  |  |  |  |
| 0 | 138 (33.1) | 100 (33.9) | 37 (31.1) | 0.805 |
| 1 | 133 (31.9) | 95 (32.2) | 38 (31.9) |  |
| ≥ 2 | 146 (35.0) | 100 (33.9) | 44 (37.0) |  |
| Self-rated health, n (%) [n=428] |  |  |  |  |
| Very poor, poor or fair for age | 170 (39.7) | 119 (39.4) | 51 (41.5) | 0.694 |
| Good or excellent for age | 258 (60.3) | 183 (60.6) | 72 (58.5) |  |

<sup>a</sup> 4 participants did not report their age, birth year or age group; <sup>b</sup> Proportion greater than that of the Spanish (p=0.001) and Punjabi (p=0.011) CTM programs; <sup>c</sup> Proportion greater than that of South Asian (p=0.004) and Latin American (p=0.001) participants; <sup>d</sup> Proportion greater than Indo-Aryan- (p=0.016) and Spanish-speaking (p=0.002) participants.

Loss to follow-up (n=110, 24.5%) varied across ethnocultural groups and prevalence of chronic conditions; however, pairwise differences were not evident after adjustment for multiple comparisons (Supplementary Table 1). Across other sociodemographic outcomes, participants lost to follow-up did not differ from those who completed CTM. Reasons for withdrawal from the CTM program as reported by activity coaches for 68 participants included scheduling difficulties (n=20, 29.4%), health concerns/injury (n=14, 20.6%), not interested/did not see benefit (n=10, 14.7%), family complications / moved (n=8, 11.8%), and transportation challenges (n=3, 4.4%). Reasons for withdrawal were unknown in 13 (17.4%) participants.

### CTM implementation

#### Self-efficacy

All coaches (n=13) responded to the training feedback questionnaire. Coaches were very or extremely satisfied with the content and delivery of the four CTM training modules (all coaches rated their level of satisfaction as 4 or 5 out of 5). Coaches felt confident they could apply their training to upcoming program(s) (all coaches rated their level of confidence as 4 or 5 out of 5).

#### Dose delivered

Coaches conducted one-to-one consultations with all participants in 27 (73%) programs. Coaches delivered all (8/8) group meetings in 36 of 37 programs. One coach delivered seven of eight group meetings before transitioning to another role in the organization; a substitute coach delivered the last group meeting.

#### Fidelity to core functions

In 33 programs (89.1%), coaches provided opportunities at all group meetings for peer or group check-ins to revisit goals. In all programs coaches provided educational content and opportunities for resource sharing (i.e., coach shared resources with participants and/or participants shared with each other). In all but one program, coaches encouraged peer check-ins at each group meeting, and in 34 programs (91.9%), coaches led movement breaks at all group meetings.

During one-to-one consultations, 93.0% (n=304) participants reported that their coach helped them set physical activity-related goals, and 84.4% (n=276) reported that their coach helped them create an action plan. Regarding group meetings, participants reported that coaches provided opportunities during most (4-7) or all group meetings to revisit goals with another member of the group (n=241, 73.9%), learn about a health topic (n=278, 85.0%) and share resources (n=248, 75.8%), and encouraged them to connect with a group member outside of the regular meeting (n=260, 79.5%). Most participants (n=259, 79.2%) checked in with peers outside of the group meeting (optional component of CTM). Social connection (n=150, 57.9%) and motivation (n=81, 31.3%) were the main perceived benefits of the peer check-ins.

#### Adaptation

Twelve coaches reported adaptations to the CTM program and implementation strategies. These adaptations represented five themes: 1) adapted group meeting slides to improve cultural and linguistic resonance; 2) added information, resources or activities to group meetings; 3) group meeting logistics; 4) included guest speakers and peer volunteers and; 5) skipped/removed/tailored elements of group meetings (Supplementary File 1). In 11 programs (5 Punjabi, 2 Chinese, and 4 Farsi), 1 to 3 volunteers attended group meetings and helped with activities such as movement breaks, serving refreshments, and data collection.

#### Dose received

Of the 450 participants who consented to be evaluated, 446 (99.1%) attended one or more group meetings; 386 (85.8%) participants attended 4 or more (≥50%) group meetings; and 143 (31.9%) attended all 8 group meetings.

#### Participant responsiveness

Coaches deemed participants to be very to extremely interactive in most (n=34, 91.9%) CTM programs; participants were enthusiastic, interested, and engaged with CTM content and each other at most or all group meetings. Overall, almost all participants who completed CTM (n=329, 96.6%) were either satisfied or very satisfied with the program.

### CTM effectiveness

Table 2 summarizes results of our effectiveness evaluation for the full cohort. Below, we report estimated age-group specific effects for those outcomes with an age x time interaction at p<0.1.

**Table 2.** Unadjusted baseline and 3-month values and adjusted effect estimates for physical activity (days/week, meeting guidelines), mobility limitation, social isolation, and loneliness. Baseline and 3-month values are unadjusted mean (SD) for continuous outcomes and n (%) for physical activity guidelines and mobility limitation. Effect estimates are adjusted mean differences (physical activity days/week, social isolation, loneliness) or odds ratios (OR; physical activity guidelines, mobility limitation), with 95% confidence intervals (CI), derived from mixed-effects linear or logistic regression models. The number of participants with non-missing data at each timepoint is provided for each outcome.

| **Outcome** | **Baseline** | **3-months** | **Effect (95% CI)<sup>a</sup>** | **p-value** | **Age x Time Interaction<sup>b</sup>** | **p-value** |
|---|---|---|---|---|---|---|
| **Physical activity**<br>(# days/week > 30 min) | 2.8 (2.3)<br>n=424 | 4.3 (2.1)<br>n=323 | 1.6 (1.3, 1.8) | <0.001 | -0.603 (-1.206, -0.001) | 0.050 |
| **Physical activity guidelines**<br>(# (%) meeting 3 days/week of ≥30 min) | 219 (51.3%)<br>n=424 | 265 (81.5%)<br>n=323 | OR=5.8 (3.7, 9.2) | <0.001 | 0.46 (0.20, 1.05) | 0.066 |
| **Mobility limitation**<br>(# (%) reporting any limitation) | 207 (48.7%)<br>n=425 | 136 (42.1%)<br>n=323 | OR=0.53 (0.33, 0.85) | 0.008 | 1.6 (0.6, 4.6) | 0.369 |
| **Social Isolation**<br>(score, 0–15) | 10.3 (3.1)<br>n=417 | 11.5 (2.6)<br>n=316 | 1.2 (0.8, 1.6) | <0.001 | -0.78 (-1.57, 0.01) | 0.053 |
| **Loneliness**<br>(score, 3–9) | 4.4 (1.5)<br>n=385 | 4.3 (1.5)<br>n=302 | -0.08 (-0.27, 0.11) | 0.422 | -0.30 (-0.72, 0.12) | 0.166 |

<sup>a</sup> Models for physical activity and social isolation included random intercepts for coach, program, and participant. Models for meeting physical activity guidelines and mobility limitation included random intercepts for coach and participant; the program-level random intercept could not be estimated for these outcomes and was omitted. For loneliness, we retained a random intercept for participant only. Models including additional random intercepts for program and/or coach converged, but variance estimates for these levels were consistently negligible and not distinguishable from zero, and estimates for the fixed effects were unchanged; we therefore fit a model with a random intercept for participant only. All models included age group (<75, ≥75), gender, ethnocultural CTM program, and an age group × time interaction; physical activity models additionally adjusted for baseline mobility, mobility-limitation models additionally adjusted for number of chronic conditions, and social isolation models additionally adjusted for household type.
<sup>b</sup> Exponentiated interaction coefficient for physical activity guidelines and mobility limitation. A value below 1 indicates a smaller relative increase in the odds among participants ≥ 75 years whereas a value > 1 indicates a larger relative increase in the odds among participants ≥ 75 years.

#### Physical activity

Among all participants physical activity increased from baseline to 3 months after adjusting for covariates, as did the odds of meeting physical activity guidelines. Change in physical activity outcomes was slightly greater among younger participants (+1.7 days/week; 95% CI: 1.4, 2.0 and OR=7.5; 95% CI: 4.3, 13.1) compared with older participants (+1.1 days/week; 95% CI: 0.6, 1.6 and OR=3.4; 95% CI: 1.7, 6.9).

#### Mobility

Among all participants, the odds of having a mobility limitation decreased from baseline to 3 months. There was no evidence that this change differed by age group.

#### Social isolation

Social isolation score increased (indicating a decrease in social isolation) among all participants. Change in social isolation score was larger among younger participants (+0.98; 95% CI: 0.50, 1.45) than older participants (+0.65; 95% CI: -0.05, 1.35).

#### Loneliness

Among all participants, loneliness score did not change significantly between baseline and 3 months. At baseline and 3 months, respectively, 22.7% (n=88) and 21.8% (n=66) of participants self-rated as lonely.

## DISCUSSION

Ethnoculturally diverse older adults face numerous health inequities. These include barriers to healthcare access (Lin, 2022) and higher rates of chronic disease (Lin and Fang, 2023). Despite these (and other) inequities, few effective health-promoting programs are tailored for different ethnocultural groups of older adults; this is especially true in Canadian cities (Ali et al., 2023; Salma et al., 2024). Through an equity-oriented implementation science approach, we partnered with community organizations serving four ethnoculturally diverse populations in Metro Vancouver to address this knowledge gaps. Our findings extend the evidence base—they indicate that the ethnoculturally adapted CTM program was delivered as intended and was associated with improvements in older adults’ physical activity, mobility, and social isolation. We discuss these findings in the context of our previous studies as we first consider implementation and then program effectiveness.

### Adapted CTM programs were implemented successfully

In close partnership with community organizations, CTM programs adapted for Punjabi-, Farsi-, Spanish- and Chinese-speaking older adults were implemented successfully; organizations adopted CTM, reached their intended ethnocultural population, and delivered CTM with fidelity. Factors that contributed to implementation effectiveness align with what we reported previously for CTM (Nettlefold et al., 2024; Sims-Gould et al., 2019). First, and foundational, we used a CBPR approach to establish trusting relationships with community organizations that delivered adapted CTM programs. This approach emphasizes cultural humility, equitable engagement of community and capacity building (Chowdhury et al., 2026; Wallerstein and Duran, 2018; Wallerstein et al., 2020). Community relationships, which took time to develop and were based on mutual respect and reciprocity (Chowdhury et al., 2026; Macdonald et al., 2026), facilitated equity-driven implementation of CTM.

Second, to adapt CTM for the Farsi-, Spanish- and Chinese-speaking communities, our support team drew on experience from the systematic process used to adapt CTM for Punjabi-speaking older adults (Macdonald et al., 2026). Lessons learned from the Punjabi adaptation included the importance of having coaches who share a similar cultural and linguistic background with CTM participants, translating CTM promotion and recruitment materials, and including culturally relevant content in group meetings. We applied these learnings to adapt CTM for three other ethnocultural groups. Coaches, who were cultural insiders (Suwankhong and Liamputtong, 2015), adapted the program in other ways to enhance cultural and linguistic relevance and improve fit with older adult participants. These adaptations did not compromise core functions of CTM.

Third, the support team followed an equitable implementation roadmap (Franke et al., 2026) to enhance community partners’ readiness to adopt and implement the adapted CTM program. They worked with eight community partners to identify implementation context and barriers to implementation. With this information they were able to tailor and align implementation strategies. Support teams (or systems) bridge the gap between research knowledge and real-world practice by building capacity within organizations to implement evidence-based interventions that reach diverse populations (Acosta et al., 2024; Wandersman et al., 2008). Importantly, an equity-oriented approach seeks to “redress power imbalances and work in harmony with community organizations” (Franke et al., 2026).

### Adapted CTM programs effectively enhanced health outcomes

The positive changes we observed in participant-level outcomes (physical activity, mobility and social isolation), were similar in magnitude to those we observed in previous CTM cohorts (McKay et al., 2018; McKay et al., 2023; Nettlefold et al., 2024). This finding suggests that behaviour change techniques could be effectively utilized in adapted CTM programs to improve health outcomes of older adults. We adapted CTM based on contextual factors such as social support and enjoyability, ethnocultural tailoring of program materials and group meeting structure, coach characteristics (i.e., cultural and linguistic background) and removed barriers to participation (i.e., offered in local community and in participants’ language of choice). These factors are known to increase effectiveness of physical activity interventions in both immigrant and broader older adult populations (Salma et al., 2024; Zubala et al., 2017).

For physical activity, the average increase (+1.6 days/week over 30 min) was modest and similar to previous CTM studies (McKay et al., 2018; McKay et al., 2023; Nettlefold et al., 2024). Yet at follow-up >80% of participants met physical activity guidelines, which is substantially higher than population-based Canadian data for older adults as determined using accelerometry (29.8% for adults aged 65-79 years; using the threshold of 150 min/week) (Center for Surveillance and Applied Research, 2025). While these figures aren’t directly comparable due to differences in measurement of physical activity, we note two factors that may contribute to the higher proportion of active CTM participants beyond program effectiveness. First, at baseline, more than half of participants (51.3%) met physical activity guidelines. This may be due, in part, to the influence of ethnocultural context on participants’ responses to the single-item physical activity measure. Although guidelines exist for ethnoculturally adapting measurement tools to align with participants (Epstein et al., 2015), we did not do so for the single-item measure (or other questionnaires used in this study). Second, although CTM is intended for low-active older adults, community organizations are responsible for participant enrollment into CTM. Anecdotally (from activity coaches at some organizations), some participants who were already quite active joined CTM for the social connections in a program available in their own language. Future studies should consider using culturally adapted self-report measures and consider reasons for joining the health-promoting program.

Following participation in CTM, older adults had approximately half the odds of reporting a mobility limitation as compared with baseline. Consistent with our previous studies (McKay et al., 2018; McKay et al., 2023; Nettlefold et al., 2024), this is an encouraging finding given the high prevalence of mobility limitation at baseline (48.7%). Mobility is fundamental to healthy aging and a core domain of age-friendly cities frameworks (World Health Organization, 2007). Mobility supports older adults’ independence, community participation, and ability to age in place (Webber et al., 2010; World Health Organization, 2007). We were unable to determine how participants’ goal setting and chosen activities during CTM influenced change in mobility; however, increased physical activity and social connections likely played a role (Corbett et al., 2018; Neil-Sztramko et al., 2022).

Social connections were developed through group meetings and peer check-ins outside of CTM group meetings. This may have contributed to decreased social isolation scores among participants. In recent CTM programs (delivered between 2020 and 2022) peer check-ins were infrequent (e.g., only 23% of participants did peer check-ins outside of group meetings (Nettlefold et al., 2024)). In contrast, almost 80% of participants in adapted programs reported connecting with a CTM peer outside of scheduled programs; social connection and enhanced motivation were the main benefits of these check-ins. This finding is particularly meaningful as ethnoculturally diverse older adults may experience many barriers to community-based social engagement such as linguistic isolation, transportation barriers, racism, and marginalization (Guruge et al., 2025; Joshi et al., 2025). These barriers accompany other common risk factors for social isolation among all older adults—mobility limitations and cognitive factors, among others (National Academies of Sciences, 2020).

The increase in social connections among CTM participants did not translate into decreased feelings of loneliness. Although loneliness and social isolation are different constructs, both are linked to poor cardiovascular and mental health outcomes (Leigh-Hunt et al., 2017). At baseline almost 25% of participants reported feeling lonely (loneliness score ≥ 6) whereas 36% reported no feelings of loneliness (loneliness score of 3). This skewed distribution likely limited our ability to detect an improvement in loneliness score in this cohort. Anecdotally, our cultural insider and support team members reported that some participants shared nuanced experiences related to loneliness that were not fully reflected in their responses to the loneliness questionnaire. In some cases, participants chose not to respond to the questions (i.e., at baseline 11.2% of participants did not complete the loneliness questionnaire as compared with <2% of participants in previous CTM studies). Cultural norms, lack of linguistic resonance and/or expectations around disclosure (particularly when assistance from the support team was required to complete the questionnaire) may have shaped how participants understood and responded to the loneliness questionnaire. We used the 3-item UCLA questionnaire to assess loneliness and while this tool is widely used, it does not capture the social, emotional and cultural aspects of loneliness (Smith and Victor, 2019). Future studies of loneliness in ethnoculturally diverse groups of older adults should consider factors such as cultural background and expectations, structure of one’s social network, level of community engagement, and feelings of community belonging (De Jong Gierveld et al., 2015).

### Limitations

Our pragmatic, community-based research is not without limitations, some of which we have discussed previously (i.e., lack of control group, use of self-report measures) (McKay et al., 2018; McKay et al., 2023; Nettlefold et al., 2024). Specific to the current study, we acknowledge two limitations. First, although our cohort comprised older adults from four ethnoculturally diverse groups, most participants were women and most lived in Canada for more than two decades. This limits the generalizability of our findings. Well-considered, tailored strategies are needed to engage older men and newcomers to Canada (Ali et al., 2023; Sharp et al., 2025). Second, we were not powered to assess CTM effectiveness within each ethnocultural group independently (i.e., we did not include a group x time interaction). However, given that CTM’s core functions did not change and adapted programs were implemented effectively, we expect that participant-level benefits may be similar across ethnocultural groups. It seems possible to “borrow strength” from previous effectiveness studies if the adapted evidence-based intervention maintains its core functions (Aarons et al., 2017). Future research might evaluate effectiveness of adapted health-promoting programs (like CTM) that are specifically tailored for different ethnocultural groups.

## Conclusion

It is possible to effectively adapt and implement health-promoting programs in different ethnocultural groups of older adults who live in cities—and realize health benefits. Importantly, effective implementation depends on forming authentic, trusted partnerships with community organizations that routinely engage with ethnoculturally diverse groups of older adults. Municipal, provincial and federal policies and financial investments that build these organizations’ capacity to implement effective healthy aging programs are long overdue. However, how different backgrounds, cultures and histories lead to economic, social and health disparities is complex (Karki et al., 2023). Ultimately, research needs to disentangle factors that shape health equity and subsequent health outcomes, and to advance equitable access to health-promoting programs in cities across Canada.

## Supplementary Files

**Supplementary File 1.** Coding of adaptations to Choose to Move made by activity coaches during delivery of the ethnoculturally adapted programs. We used the FRAME (Wiltsey Stirman et al., 2019) and FRAME-IS (Miller et al., 2021) to capture what was modified, the nature and timing of the modification, the level of delivery affected (e.g., participant-facing materials, program delivery), the goal of the modification, and the rationale (e.g., cultural relevance). The Microsoft Excel coding template is based on the template used by Mangale et al. (Mangale et al., 2023).

## Declaration of generative AI and AI-assisted technologies in the manuscript preparation process

During the preparation of this work the authors used Claude (Version 5 Sonnet, Anthropic) to improve clarity and wording of the text and to help draft and check statistical code and methods descriptions. After using this tool, the authors reviewed and edited the content as needed and take full responsibility for the content of the publication.

## CRediT statement

**Heather Macdonald:** Conceptualization, Methodology, Formal analysis, Data curation, Writing – Original Draft, Visualization. **Heather McKay:** Conceptualization, Methodology, Writing – Review & Editing, Supervision, Funding acquisition. **Lindsay Nettlefold:** Conceptualization, Methodology, Writing – Review & Editing. **Thea Franke:** Conceptualization, Methodology, Formal analysis, Writing – Review & Editing. **Harveen Basra:** Investigation, Writing – Review & Editing. **Joanie Sims Gould:** Conceptualization, Methodology, Writing – Review & Editing, Supervision, Funding acquisition.

## Clinical Trials Registration

NCT06252259; Registration date: February 1, 2024

## Data Availability

All data produced in the present study are available upon reasonable request to the authors.

## Acknowledgements

We are grateful for the ongoing support of Choose to Move from the BC Ministry of Health, the Active Aging Society and delivery partner organizations. We thank all the older adults who participated in the adapted Choose to Move programs. Finally, we are grateful for the dedication of staff and trainees from the Active Aging Research Team who lead operations and evaluation of CTM.

---

**Supplementary Table 1.** TIDieR (Template for Intervention Description and Replication) checklist for Choose to Move (CTM) adapted for ethnocultural populations.

| **Item No.** | **Item** |
|---|---|
| **1.** | **BRIEF NAME: Provide the name or a phrase that describes the intervention.** |
|  | Choose to Move – Ethnocultural Adaptation |
| **2.** | **WHY: Describe any rationale, theory, or goal of the elements essential to the intervention** |
|  | *Rationale:* Choose to Move (CTM) is a 3-month effective health promotion program for low active, community-dwelling older adults living in British Columbia, Canada. Short term effectiveness of CTM is well-established but previous studies reached primarily white women in urban centres (McKay et al., 2018; McKay et al., 2023; Nettlefold et al., 2024). In response, with community partners we adapted CTM for older adults across four ethnocultural populations.<br>*Theory (intervention):* As in the initial CTM program, ethnoculturally adapted CTM programs were based on principles derived from social cognitive theory (Stewart et al., 1997). CTM program elements (eight group meetings, single one-to-one consultation) delivered over three months included specific behaviour change techniques (Michie et al., 2013) (core functions; essential elements thought to drive behaviour change (Hawe et al., 2004)).<br>*Theory (implementation):* Implementation was guided by the Framework for Effective Implementation (Durlak and DuPre, 2008) which embeds the Interactive Systems Framework within a socio-ecological model. We used a suite of implementation strategies to support delivery (Franke et al., 2026). |
| **3.** | **WHAT: Materials: Describe any physical or informational materials used in the intervention, including those provided to participants or used in intervention delivery or in training of intervention providers. Provide information on where the materials can be accessed (e.g. online appendix, URL).** |
|  | *Activity coaches:* CTM was delivered by activity coaches. Coaches completed online training modules that were adapted for the ethnocultural programs. Coaches received administrative documents (attendance record, sample email), slide decks, and supporting resources for each group meeting. Each slide deck included an icebreaker activity, a group check in, information on a health-related topic, guided discussion questions, time to share resources and a group challenge. Example topics are staying safe when exercising, fall prevention, cognitive health, and mindfulness.<br>*Older adults:* Participants received a two-page meeting summary via email to support their engagement in CTM. Materials are not publicly available but may be requested through the author team. |
| **4.** | **PROCEDURES Describe each of the procedures, activities, and/or processes used in the intervention, including any enabling or support activities.** |
|  | *Implementation*<br>- Program implementation was supported by a support team (Central Support Unit) housed within the Active Aging Society (AAS, https://www.activeagingsociety.org/). The CSU worked with the delivery partner organizations to create the delivery agreement, train activity coaches, provide resources (e.g., all program materials including administrative documents, group meeting slides and group meeting summaries), and provided ongoing support and consultation as needed.<br>- Activity coaches participated in a CTM community of practice.<br>*Intervention*<br>- Activity coaches (hired by each delivery partner organization) facilitated group meetings in person at the delivery partner organization. Group meetings incorporated specific core functions (behaviour change techniques (Michie et al., 2013)); each meeting included information on a health-related topic and opportunities to discuss and share resources and socially connect with other participants. |
| **5.** | **WHO PROVIDED: For each category of intervention provider (e.g. psychologist, nursing assistant), describe their expertise, background and any specific training given.** |
|  | CTM was delivered by trained activity coaches hired by the community-based delivery partners. Coaches were trained fitness leaders with older adult specialization and had completed CTM training (~8 hr in-person or online with refresher/update training as needed). |
| **6.** | **HOW: Describe the modes of delivery (e.g. face-to-face or by some other mechanism, such as internet or telephone) of the intervention and whether it was provided individually or in a group** |
|  | CTM was delivered face-to-face to groups of participants. |
| **7.** | **WHERE: Describe the type(s) of location(s) where the intervention occurred, including any necessary infrastructure or relevant features.** |
|  | CTM group meetings took place at delivery partner organizations. |
| **8.** | **WHEN AND HOW MUCH: Describe the number of times the intervention was delivered and over what period of time including the number of sessions, their schedule, and their duration, intensity or dose.** |
|  | Each participant had a single one-on-one consultation with their activity coach. Eight CTM group meetings took place over three months. |
| **9.** | **TAILORING: If the intervention was planned to be personalised, titrated or adapted, then describe what, why, when, and how.** |
|  | The CSU works with activity coaches to tailor implementation strategies as needed to support delivery.<br>CTM participants work with their activity coach to set goals and tailor a personalized action plan that aligns with their interests, abilities, and available resources. |
| **10.** | **MODIFICATIONS: If the intervention was modified during the course of the study, describe the changes (what, why, when, and how).** |
|  | *Implementation strategies*: The CSU works with activity coaches to tailor implementation strategies as needed to support delivery.<br>*Program*: Activity coaches occasionally tailored program elements for their groups (e.g., sourcing and sharing additional culturally relevant resources). Supplemental File 1 summarizes these adaptations. |
| **11.** | **HOW WELL: Planned: If intervention adherence or fidelity was assessed, describe how and by whom, and if any strategies were used to maintain or improve fidelity, describe them.** |
|  | *Coaches*: Activity coaches completed an online (REDCap) questionnaire at the end of each CTM program and indicated how many group meetings they delivered, if they supported participants to set goals and create an action plan during a one-to-one consultation, and if at each group meeting, they provided an opportunity for peer or group check-ins to revisit goals, provided educational content and an opportunity for resource sharing, and encouraged participants to connect with peers outside of group meetings.<br>*Older adults*: Activity coaches completed an online (REDCap) group meeting attendance record for each participant in each CTM group and recorded if each participant attended a one-to-one consultation. Older adults completed a program feedback questionnaire at the end of the program (3 months; dose received, participant responsiveness). |
| **12.** | **HOW WELL (ACTUAL): If intervention adherence or fidelity was assessed, describe the extent to which the intervention was delivered as planned.**<br>*Coaches*: Coaches conducted one-to-one consultations with all participants in 27 (73%) programs. Coaches delivered all (8/8) group meetings in 36 of the 37 programs. One coach delivered seven of eight group meetings. In 33 programs (89.1%), coaches provided opportunities at all group meetings for peer or group check-ins to revisit goals. In all programs coaches provided educational content and opportunities for resource sharing (i.e., coach shared resources with participants and/or participants shared with each other). In all but one program, coaches encouraged peer check-ins at each group meeting, and in 34 programs (91.9%), coaches led movement breaks at all group meetings.<br>*Older adults*: During one-to-one consultations, 93.0% (n=304) participants reported that their coach helped them set physical activity related goals, and 84.4% (n=276) reported that their coach helped them create an action plan. Regarding group meetings, participants reported that coaches provided opportunities during most (4-7) or all group meetings to revisit goals with another member of the group (n=241, 73.9%), learn about a health topic (n=278, 85.0%) and share resources (n=248, 75.8%), and encouraged them to connect with a group member outside of the regular meeting (n=260, 79.5%). Most participants (n=259, 79.2%) checked in with peers outside of the group meeting (optional component of CTM). Social connection (n=150, 57.9%) and motivation (n=81, 31.3%) were the main perceived benefits of the peer check-ins.<br>Of the 450 participants who consented to the evaluation, 446 (99.1%) attended one or more group meetings; 386 (85.8%) participants attended 4 (≥50%) or more of the group meetings; and 143 (31.9%) attended all 8 group meetings. |

**Supplemental Table 2.** Baseline socio-demographic characteristics of participants who completed the Choose to Move (CTM) program and those lost to follow-up. Values are n (%) or mean (standard deviation).

|  | **Completed CTM & evaluation** | **Lost to follow-up** | **p-value** |
|---|---|---|---|
| Participants, n (men / women) | 327 (71 / 256) | 122 (22 / 100) | 0.392<sup>a</sup> |
| % (men) | 28.7% | 21.1% |  |
| # of participants by delivery partner organization, n (1 / 2 / 3 / 4 / 5) | 37 / 11 / 26/ 33 / 48 | 16 / 6 / 13 / 6 / 11 | 0.175 |
| Age, mean (SD) | 71.6 (6.0) | 71.2 (6.0) | 0.406 |
| Age category, n (%) |  |  |  |
| <75 years | 232 (73.7%) | 83 (69.2%) | 0.648 |
| ≥75 | 93 (28.6%) | 37 (30.8%) |  |
| CTM group, n (%) |  |  |  |
| Punjabi | 181 (55.4%) | 70 (57.4%) | 0.038<sup>b</sup> |
| Persian | 72 (22.0%) | 14 (11.5%) |  |
| Spanish | 46 (14.1%) | 22 (18.0%) |  |
| Chinese | 28 (8.6%) | 16 (13.1%) |  |
| Ethnic origin, n (%) |  |  |  |
| South Asian | 181 (55.4%) | 69 (56.6%) | 0.186 |
| West Asian | 71 (21.7%) | 14 (11.5%) |  |
| Latin American | 40 (12.2%) | 19 (15.6%) |  |
| East and Southeast Asian | 27 (8.3%) | 16 (13.1%) |  |
| White | 3 (1.0%) | 2 (1.6%) |  |
| Mixed | 4 (1.2%) | 2 (1.6%) |  |
| Other | 1 (<1%) | 0 |  |
| Years in Canada | 23.0 (18.0) | 22.2 (17.1) | 0.694 |
| Primary language spoken at home, n (%) |  |  |  |
| Indo-Aryan (Punjabi, Hindi, Urdu, Marathi | 164 (50.2%) | 64 (53.3%) | 0.061 |
| Indo-Iranian (Farsi, Dari, Pashto) | 64 (19.6%) | 10 (8.3%) |  |
| Spanish | 42 (12.8%) | 20 (16.7%) |  |
| Chinese (Mandarin, Cantonese) | 25 (7.7%) | 15 (12.5%) |  |
| English | 21 (6.4%) | 6 (5.0%) |  |
| Other | 11 (3.4%) | 5 (4.2%) |  |
| Living arrangement |  |  |  |
| Alone | 49 (15.2%) | 18 (15.3%) | 0.091 |
| Single generation (with spouse, friends or siblings) | 105 (32.6%) | 25 (21.2%) |  |
| Intergenerational (with children or grandchildren) | 92 (28.6%) | 45 (38.1%) |  |
| Multi-generational (with children and grandchildren) | 76 (23.6%) | 30 (25.4%) |  |
| Educational attainment, n (%) |  |  |  |
| Secondary or less | 149 (47.1%) | 51 (47.7%) | 0.509 |
| Some trade, technical school or college | 60 (19.0%) | 25 (23.4%) |  |
| Some university | 107 (33.9%) | 31 (29.0%) |  |
| Chronic conditions, n (%) |  |  |  |
| 0 | 109 (34.1%) | 29 (29.9%) | 0.045<sup>b</sup> |
| 1 | 109 (34.1%) | 24 (24.7%) |  |
| ≥ 2 | 102 (31.9%) | 44 (45.4%) |  |
| Self-rated health, n (%) |  |  |  |
| Very poor, poor or fair for age | 122 (38.2%) | 48 (44.0%) | 0.286 |
| Good or excellent for age | 197 (61.8%) | 61 (56.0%) |  |
| Physical activity (# days/week > 30 min), mean (SD) | 2.8 (2.3) | 2.8 (2.5) | 0.983 |
| Mobility limitations (walk and/or stair), n (%) |  |  |  |
| Yes | 159 (49.5%) | 53 (47.3%) | 0.687 |
| No | 162 (50.5%) | 59 (52.7%) |  |
| Social isolation (score, 0–15), mean (SD) | 10.3 (3.2) | 10.2 (2.9) | 0.848 |
| Loneliness (score, 3–9), mean (SD) | 4.4 (1.5) | 4.5 (1.5) | 0.548 |

<sup>a</sup> p-value for gender comparison between groups
<sup>b</sup> p-value for overall test of association; pairwise comparisons with Bonferroni correction were not statistically significant.

